# Contributions of functional near-infrared spectroscopy to early intervention for infants with hearing loss III: Infants diagnosed with a mild bilateral hearing loss

**DOI:** 10.64898/2026.12.02.26369327

**Authors:** Colette M. McKay, Julia Wunderlich, Monica Fakhry, Katherine R. Henshall, Darren Mao, Gautam Balasubramanian, Demi X. Gao

**Affiliations:** Bionics Institute of Australia; The University of Melbourne, Department of Medical Bionics; The University of Melbourne, Department of Audiology and Speech Pathology; Swinburne University of Technology, School of Engineering

**Keywords:** fNIRS, mild hearing loss, hearing aids

## Abstract

**Objectives:** This study evaluated the clinical benefit of functional near-infrared spectroscopy speech sound detection and discrimination tests to evaluate the functional hearing of infants with mild permanent hearing loss.

**Design:** Sixty-one Australian paediatric audiologists were recruited to form an expert panel. Fifteen anonymous infant cases of unaided infants with mild loss (aged 3 to 17 months) were prepared and submitted to subpanels of at least 6 audiologists. Each case was presented in two versions to the same subpanel but with 2 months interval between and different identity code: one version containing all available standard audiology results for that infant (obtained from the clinical manager consisting of unaided estimated audiogram inferred from ABR and ASSR tests); the other version with the same standard results but with the addition of fNIRS detection and discrimination results. Audiologists rated their confidence in answering the question: *In your opinion, if this child had hearing aids would they benefit from them*? In an additional exploratory pilot study in two infants, the fNIRS discrimination test was repeated in a simulated aided condition, and the results compared to those in the unaided condition.

**Results:** With the addition of fNIRS test results, confidence significantly increased (p = 0.04) for judging whether the child would benefit from hearing aids. Furthermore, opinions shifted significantly towards the opinion that hearing aids *would* be of benefit when the fNIRS functional results were also considered (p = 0.004). The pilot study using simulated aids showed observably clearer fNIRS discrimination responses in the simulated aided conditions compared to unaided conditions.

**Conclusions:** **F**unctional hearing information using fNIRS tests of speech sound detection and discrimination led to audiologists being more confident in their opinions regarding the potential benefit of hearing aids for individual infants with a mild hearing loss. Except for extremely mild cases, the fNIRS results made audiologists more confident that the hearing aids *would* be of benefit. Performing function fNIRS assessments in a simulated aided condition is a potentially powerful tool for clinicians and parents for directly demonstrating the potential benefits a hearing aid.

## INTRODUCTION

Infants with a mild permanent hearing loss constitute as much as 50% of all infants with permanent hearing loss. For example, an Australian epidemiological study (Russ et al., 2003) found that 40% of children who received hearing aids in the first 6 years of life had a mild hearing loss. Although newborn screening, by design, misses many of these infants, an Australian data base (Sung et al., 2019) indicated that, of those with a permanent loss identified via newborn screening, up to 24% of have a mild hearing loss. The questions of if, and when, to provide hearing aids to infants with a mild hearing loss are ones that still lack clear evidence or consensus and there are no global clinical guidelines. This lack of consensus leaves clinicians uncertain of what to recommend to parents, and the latter are often left to decide on their own with little reliable information to support their decision. This study investigated the benefit for clinical decision-making of assessing functional hearing in these infants using functional near-infrared spectroscopy (fNIRS).

There is little doubt that mild bilateral hearing loss can have a significant impact on children reaching, or at, school age. Such children, when undiagnosed, exhibit warning signs such as absentmindedness, speech and language delays and behavioural disorders, which can prompt the seeking of a diagnosis (Colin et al., 2022). In a longitudinal retrospective study, Colin et al. (2022) found that difficulties were clearly seen in speech detection thresholds and phoneme discrimination at conversational levels (55 dB SPL and 65 dB SPL), as were the benefits of hearing aids. However, the benefits varied among the children. Similarly, Wang et al. (2019) studied 11-year-olds with slight or mild hearing loss and showed significant deficits in a wide range of academic and psychosocial factors that were correlated with degree of hearing loss. A 2016 review (Winiger et al., 2016) found that some individuals have no observable speech/lanaguge or academic difficulties, while others experience considerable difficulty that could persist into adulthood.

Although the long-term deleterious effects of untreated mild hearing impairment are well established, supporting the benefits of hearing aids by school age, there is not the same clarity of research evidence for benefits of hearing aids that are provided in the infant years. Since the introduction of newborn screening, many infants with mild loss are being diagnosed, but studies with these infants are rare and have variable outcomes. Ching et al. (2017), for example, studied the effect of age of intervention between 3 and 24 months on language outcomes at 5 years for infants with hearing loss of different degrees and found that the effect increased with degree of loss right down to 3 months. The cohort with a mild hearing loss followed the same pattern of mean benefits for language development as those with greater hearing loss (largest benefits of 3 vs 6 months and 6 vs 12 months compared to benefits of 12 vs 18 and 18 vs 24 months), however the benefits were smaller and did not reach statistical significance. On the other hand, (Tomblin et al., 2014) in a study of 3-5 year olds with hearing loss, including mild loss, who were identified via newborn screening, found that benefits in speech and language measures in the mild group were associated with the duration of hearing aid use.

The difficult question then, for parents of infants with mild loss identified via newborn screening, is whether to accept hearing aids for their infant despite the lack of universal agreement or evidence of benefit at that early age. A study of parents’ perspectives (Fitzpatrick et al., 2016) found that they appreciated learning early about the hearing loss, were uncertain of the benefits of aids but worried about later developmental impact, and they felt that professionals minimised the importance of the loss. For audiologists, the question is whether to recommend hearing aids for these infants, and if so, how can they best facilitate acceptance by parents for provision and wearing of hearing aids? Fitzpatrick et al. (2016) concluded that audiologists need better guidelines for how to manage these infants.

In this study, we developed individual case studies of infants with unaided mild bilateral hearing loss identified via newborn screening and presented these cases to expert panels of paediatric audiologists. They were asked whether they thought a hearing aid would benefit each infant and their confidence in their answer. We tested the hypothesis that having some additional information about function hearing derived from fNIRS tests of speech sound detection and discrimination would lead to audiologists being more confident in their recommendations.

## MATERIALS AND METHODS

The study was given ethical approval by the Royal Children’s Hospital ethics committee (#90457) and is part of a wider clinical trial as recorded on clinicaltrials.com (NCT05847426), which also included infants with auditory neuropathy and aided infants with a moderate or more hearing loss. As the relevant clinical questions differ in these populations, the results for those different infant populations are published separately in two companion papers (*Contributions of functional near-infrared spectroscopy to early intervention for infants with hearing loss. I: Infants diagnosed with auditory neuropathy;* and *Contributions of functional near-infrared spectroscopy to early intervention for infants with hearing loss. II: Aided infants with sensory hearing loss*).

To avoid repeating methodological details that are common to all three papers some methods are summarised below and the reader is referred to Paper I for more detailed descriptions

### Participants

Sixty-one Australian paediatric audiologists were recruited to form an expert panel for the overall clinical trial. They were assigned randomly to subpanels of at least 6 audiologists to give their opinion on anonymous infant cases as described in detail in Paper 1, and to rate their confidence in their answers. For the infant population in this paper, audiologists with diagnostic clinical experience were assigned to the subpanels.

Fifteen case studies were developed for this infant population, using 15 infants aged 3 to 17 months (mean 7.5 months) with mild, unaided hearing loss. The study was completed independently of the care that the infant received from their own clinical manager. Each infant underwent fNIRS testing as described below, and standard audiology test results were obtained from each infant’s managing audiology clinic.

### Procedures

Table 1 shows the available standard and fNIRS audiological test results that were presented to the audiologist panel for each case study. All infants had normal tympanometry results on the day of testing for both standard and fNIRS tests, with the exception of infant #048 who had a patent gromet in the test ear on the fNIRS test day only.

**Table 1:** Case study information provided to the audiologist panels, including standard diagnostic audiology information and fNIRS test results. Infants had normal tympanometry on the day of all tests, with the exception of P048 on the day of fNIRS testing, who had a patent gromet in the left (test) ear and middle ear pathology on the right (non-test) ear.

| **Study ID** | **Standard test results<br>ABR Thresholds (in dBnHL or dBeHL)<br>ASSR Thresholds (air conduction) (0.5, 1, 2, 4 kHZ in dBeHL)<br>DPOAE or TEOAE** | **fNIRS detection /ba/ or filtered sounds (levels in dB SPL)** | **fNIRS discrimination 65 dB SPL** |
|---|---|---|---|
| **#014** | ABR (click) RE 40, LE 20 dBnHL<br>ASSR RE <20, <20, <20, 40<br>LE <20, <20, <20, 35<br>DPOAE RE Absent 2-5 kHz<br>LE Present 2-5 kHz | RE /ba/<br>Present 65 | RE<br>Ba/Bee, Ba/Ga present<br>Ba/Tee absent |
| **#O48** | ABR (click) RE & LE 55 dBnHL<br>ASSR RE 35, 25, 25, 30<br>LE 30, 20, 30, 30<br>PEACH (8m) normal range | LE /ba/<br>Present 50 | LE<br>Ba/Bee, Ba/Ga present |
| **#062** | ABR NB chirp 4 kHz<br>RE 60, LE 60 dBnHL<br>ASSR RE 5, 30, 40, 50<br>LE 5, 20, 40, 45 | Not tested | 65 dBSPL binaural<br>Ba/Bee present, Ba/Ga absent<br>50 dB SPL<br>Ba/Bee, Ba/Ga absent |
| **#074** | ABR (click) RE & LE 40 dBnHL<br>ASSR RE 50, 40, 25, 40<br>LE 50, 55, 25, 40 | RE /ba/<br>Present 65, 80<br>Absent 35, 50 | RE<br>Ba/Tee, Ba/Ga present<br>Ba/Bee absent |
| **#078** | ABR NB CE-chirp 1, 2, 4 kHz<br>RE 15, 15, 35 LE 20, 15, 30 dBnHL<br>ASSR RE 5, 5, 10, 25<br>LE 5, 5, 10, 30<br>TEOAE LE & RE present 1-3 kHz,<br>absent 4 kHz | RE /ba/<br>Present 35, 50, 65, 80 | RE<br>Ba/Tee, Ba/Bee, Ba/Ga all absent |
| **#082** | ABR NB CE-Chirp 4 kHz<br>RE 30, LE 35 dBnHL<br>ASSR RE 5, 30, 25, 30<br>LE 25, 30, 30, 25<br>TEOAE LE & RE absent 1-5 kHz | LE /ba/<br>Present 65 | LE<br>Ba/Bee present<br>Ba/Ga absent |
| **#100** | ABR NB CE-chirp 1, 2, 4 kHz<br>RE 20, 25, 30 LE 16, 20, 30 dBeHL<br>ASSR RE 10, 15, 30, 20<br>LE 10, 20, 25, 20<br>TEOAE<br>RE present 1, 1.5, 3 kHz<br>LE present 1-4 kHz | LE Filtered 1 kHz<br>Present 65, 80<br>Absent 35, 50<br>LE Filtered 4 kHz<br>Present, 50, 65, 80<br>Absent 35 | LE 65 dBSPL<br>Ba/Bee present<br>Ba/Ga absent |
| **#104** | ABR NB CE-chirp 4 kHz<br>RE & LE 40 dBnHL<br>ASSR RE 0, 0, 15, 35<br>LE 35, 35, 30, 35<br>DPOAE RE &LE<br>Absent 0.5 - kHz | LE Filtered 4 kHz<br>Present 80<br>Absent 65, 50 | Not tested |
| **#122** | ABR NB CE-chirp 4 kHz<br>RE & LE 40 (dBeHL)<br>ASSR RE 10, 20, 30, 30<br>LE 10, 20, 30, 25<br>TEOAE RE 1 kHz only<br>LE present 1 - 1.5kHz | Not tested | LE 65 dB SPL<br>Ba/Bee present<br>Ba/Ga absent |
| **#132** | ABR NB CE-chirp 4 kHz<br>RE & LE 30 dBeHL<br>ASSR RE 5, 15, 25, 25<br>LE 5, 10, 25, 25 | Not tested | RE 65 dBSPL<br>Ba/Bee, Ba/Ga present |
| **#138** | ABR NB chirp 4 kHz<br>RE 40, LE 30 dBeHL<br>ASSR RE 50, 40, 25, 25<br>LE 60, 50, 35, 25<br>DPOAE RE & LE absent | LE /ba/<br>Present 65<br>Absent 50 | Not tested |
| **#144** | ABR BB chirp<br>RE 35, LE 30 dBnHL<br>ASSR RE 35, 35, 30, 25<br>LE 35, 40, 30, 30<br>TEOAE RE & LE absent | Not tested | RE 65 dB SPL<br>Ba/Bee Ba/Ga absent |
| **#152** | ABR NB chirp 4 kHz<br>RE 35, LE 55 dBeHL<br>ASSR RE 10, 15, 20, 20<br>LE 20, 35, 45, 45 | LE /ba/<br>Present 65<br>Absent 50 | LE 65 dB SPL<br>Ba/Bee, Ba/Ga absent |
| **#156** | ABR NB chirp 1, 2, 4 kHz<br>RE 45, 30, 25 LE 45, 45, <30 dBeHL<br>ASSR RE 40, 35, 20, 0<br>35, 35, 35, 0 | Not tested | Binaural 65 dBSPL<br>Ba/Bee, Ba/Ga absent |
| **#160** | ABR NB chirp 4 kHz<br>RE 40, LE 420 dBeHL<br>ASSR RE 10, 30, 35, 35<br>LE 35, 35, 40, 45<br>DPOAE RE & LE absent 2-5 kHz | LE /ba/<br>Present 65<br>Absent 50 | LE 65 dB SPL<br>Ba/Bee present<br>Ba/Ga absent |

#### Standard audiology tests

Each infant was diagnosed with a mild sensorineural loss via auditory brainstem response (ABR) and auditory steady-state response (ASSR). Other test results could include Otoacoustic

Emissions (DPOAE or TEOAE) and, in one case a PEACH assessment (Parents’ evaluation of aural/oral performance in children (Ching & Hill, 2007)).

#### fNIRS tests

The unaided fNIRS tests carried out for this population were the same as described in detail in Paper I, with speech sounds presented in a selected ear via earphones. The NIRScout system (NIRx, Berlin, Germany) was used with an optode montage covering left and right auditory and prefrontal regions of interest as described in (Lee et al., 2025; Lee et al., 2024). The detection and discrimination tests used a block presentation design as described in detail in those papers with the blocks separated by silence in the detection test and separated by the repeated standard sound in the discrimination test. The detection stimulus block consisted of 5.4 s of repeated /ba/ sound (or, in two cases, filtered speech and environmental sounds), presented at 65 dB SPL and in 7 cases also at higher or lower levels. The discrimination blocks, contained alternating standard (/ba/) and contrast sounds selected from [/tea/, /bee/, /ga/], and separated by continuous /ba/ repetitions, were always presented at 65 dB SPL with at least two contrasts applied to discrimination blocks in random order as described by Lee et al. (2025).

The fNIRS raw data was pre-processed as described by Lee et al. (2024) to limit the effect of movement artifacts, remove unwanted physiological responses and to convert raw signals to relative changes in oxygenated and de-oxygenated haemoglobin (HbO and HbR respectively). As described in Paper I, each detection or discrimination response was considered present or absent using a combination of subjective information (based on morphology) and objective information (based on an automatic algorithm described in McKay et al. (2023)).

#### Case preparation

Two versions or subcases were constructed for each case and sent to the same subpanel: one containing only standard audiology results (ID coded Mxxx) and one containing *both* standard and fNIRS test results (ID coded Pnnn). Strategies to prevent the panel from recognising that the two subcases were about the same infant are described in Paper I. Each case was given the same brief history: “Assume that the baby is healthy (no other medical conditions), normally developing and lives in an English-speaking family in a metropolitan area in Australia”. For easier reading, in this paper, the matched P cases will be identified with the same ID number as the M cases (e.g. infant #152 will have two case versions, M152 and P152, although they had different digit IDs when sent to the panels.)

#### Questionnaire and analysis

For each case, audiologists were asked to answer the question “*If this infant had hearing aids, in your opinion would they benefit from them?*” and to rate their confidence in their answer on a scale from 0 to 100. Additional space for optional free-text comments was provided.

Before statistical analysis, confidence ratings for each question were transformed using the arcsin-square-root transformation to reduce floor and ceiling effects. For each case, the transformed ratings for each question were averaged across the audiologists in the panel separately for the linked M and P subcases. The hypothesis that audiologists had more confidence in their answers for P cases than for M cases was tested with a one-sided paired t-test.

An additional hypothesis was tested in this population: that audiologists would be more confident that a hearing aid *would* benefit the infant when given additional functional information from fNIRS tests. This hypothesis is based on a premise that a more detailed functional assessment including speech discrimination would be more likely to highlight a disadvantage of the mild hearing loss, compared to relying solely on the estimated hearing thresholds. To do this analysis, the transformed confidence rating of each audiologist was given a negative sign if the answer was “No” and a positive sign if the answer was “Yes”. If the change in an audiologist’s signed score (P score minus M score) was positive it meant either that the audiologist was more confident of “Yes” or less confident of “No” both indicating a shift in the “Yes” direction. The mean *signed* confidence rating for each panel and case was calculated, and a one-sided paired t test was conducted again to test the hypothesis that audiologists were more confident that a hearing *would* benefit the infant.

### Pilot exploratory fNIRS tests for two of the infants (not included in clinical trial analyses)

Two infants in this study (#122 and #160) had an additional fNIRS session in which a *simulated* aided condition was tested. Both these infants had absent unaided Ba/Ga discrimination responses (Table 1). By comparing the brain responses with and without the aid simulation, a pictorial demonstration of the potential benefit of a hearing aid can be obtained. To create a simulated hearing aid, the infant’s estimated audiogram was inserted into Phonak Target hearing aid fitting software, selecting the section for mild to moderate loss. The appropriate gains were then determined for the NAL-NL2 fitting rule for the input level used in the fNIRS test, leaving additional parameters as default. The gains were then applied directly to the stimuli to be used in the fNIRS test. For each infant, the same discrimination test was run as in the unaided condition, determining responses for Ba/Bee and Ba/Ga contrasts.

## RESULTS

Table 2 shows the mean and standard deviation of (absolute) confidence of audiologist panel members for each matched M and P case, along with the number of “Yes” and “No” answers. The final column shows the average shift towards a “Yes” answer for each panel.

**Table 2.** Confidence (mean and standard deviation) of transformed confidence (in degrees) when answering the question “If this child had hearing aids, would they benefit from them?” and the number of Yes/No answers for each case. M responses are from subcases in which standard audiology test results are presented. P responses are from subcases in which standard audiology <u>plus</u> fNIRS test results are presented. Signed differences are panel average differences when No answers are assigned a negative value.

| Study ID | M responses (absolute) | P responses (absolute) | Signed difference P-M |
|---|---|---|---|
| #014 | 60.3 (25.8) 5Y/1N | 64.5 (18.9) 5Y/1N | 11.8 |
| #O48 | 61.8 (13.8) 6Y/0N | 54.4 (24.0) 5Y/1N | -14.4 |
| #062 | 73.2 (9.4) 7Y/0N | 75.0 (10.7) 7Y/0N | 1.8 |
| #074 | 68.8 (17.5) 7Y/0N | 70.4 (13.7) 7Y/0N | 1.6 |
| #078 | 63.8 (13.8) 4Y/5N | 56.2 (9.4) 6Y/3N | 25.5 |
| #082 | 55.2 (11.8) 5Y/1N | 59.9 (8.4) 5Y/1N | 5.9 |
| #100 | 48.8 (14.2) 2Y/4N | 62.4 (15.8) 5Y/1N | 65.3 |
| #104 | 62.4 (15.8) 5Y/1N | 61.7 (15.2) 6Y/0N | 19.0 |
| #122 | 59.9 (19.0) 5Y/2N | 72.8 (18.7) 6Y/1N | 23.4 |
| #132 | 47.7 (22.2) 1Y/5N | 51.8 (13.2) 1Y/5N | -3.5 |
| #138 | 73.2 (7.4) 6Y/1N | 73.2 (8.5) 7Y/0N | 27.4 |
| #144 | 70.8 (12.7) 6Y/0N | 70.1 (12.1) 6Y/0N | -0.7 |
| #152 | 54.7 (17.8) 5Y/2N | 70.3 (15.3) 7Y/0N | 42.0 |
| #156 | 64.7 (15.9) 5Y/1N | 66.9 (18.5) 6Y/0N | 17.2 |
| #160 | 73.2 (7.4) 6Y/1N | 73.2 (8.5) 7Y/0N | 11.2 |
| **MEAN** | **62.3** | **65.5** | **15.5** |

Y – Yes; N = No.

The mean absolute confidence in deciding whether a hearing aid would be of benefit was significantly higher (paired t-test, n = 15, p = 0.04) when additional fNIRS information was provided. There was also a significant overall shift towards the “Yes” answer direction (paired t-test, n = 15, p = 0.004) after fNIRS results were included.

It can be seen from Table 2 that, despite the overall preponderance of “Yes” answers, audiologists within a panel were not always fully consistent with each other in their Yes/No answers (only 4/15 M cases, and 8/15 P cases) and transformed confidence rarely neared the maximum of 90 degrees (100% confidence) reflecting the general uncertainty around the question of hearing aid benefit in these infants.

Looking at the last column of Table 2, the shift towards “Yes” varied greatly between -14 and + 65 degrees. Baby #O48, had the largest shift *away* from “Yes” (-14 degrees) and also a reduced overall (unsigned) confidence with the additional fNIRS results, despite the majority “Yes” answer preponderance. In this case there was excellent unaided fNIRS detection and discrimination responses and confidence in aid benefit may have been separately impacted by the additional tympanometry results on the day of the fNIRS testing, which indicated that the infant had received gromets previously due to middle ear pathology.

Only three infant M cases elicited a majority “No” response with standard results only, and these have the lowest estimated hearing thresholds of the group, as could be expected. For two of these infants (#078 and #100), the addition of fNIRS results *changed* the majority “No” opinion to a majority “Yes” opinion. Infant #078 has an estimated mild loss only at 4 kHz, and fNIRS indicated that the infant could hear /ba/ down to 35 dB SPL. However, no discrimination responses could be detected, suggesting that the high frequency loss was impacting speech discrimination. Infant #100 only has one estimated threshold above 20 dBeHL in each ear at mid frequencies. This infant showed fNIRS detection of filtered speech at 65 dB SPL at 1 and 4 kHz and present Ba/Bee discrimination responses. However, there were missed detections at lower intensities (35 dB SPL at 4 kHz and 50 dB SPL at 1 kHz) and no discrimination response found to Ba/Ga. The third infant (#132) has ASSR estimated thresholds at 25 dBeHL at 2-4 kHz. The excellent fNIRS discrimination results (present discriminations of Ba/Bee and Ba/Ga) confirmed the “No” opinions with slightly higher mean overall confidence.

### Pilot testing: the effect on discrimination responses with a simulated hearing aid

Figure 1 shows the fNIRS discrimination responses of the two infants who were tested with and without a simulated hearing aid with an input signal of 65 dB SPL. In both infants, the unaided response to Ba/Ga was not significant and deemed absent. In the simulated aided condition, however, both responses are very clear and strong. The figure is a pictorial illustration of the impact of mild hearing loss on discrimination and the potential benefits language development to be gained by early hearing aid fitting.

**Figure 1.**
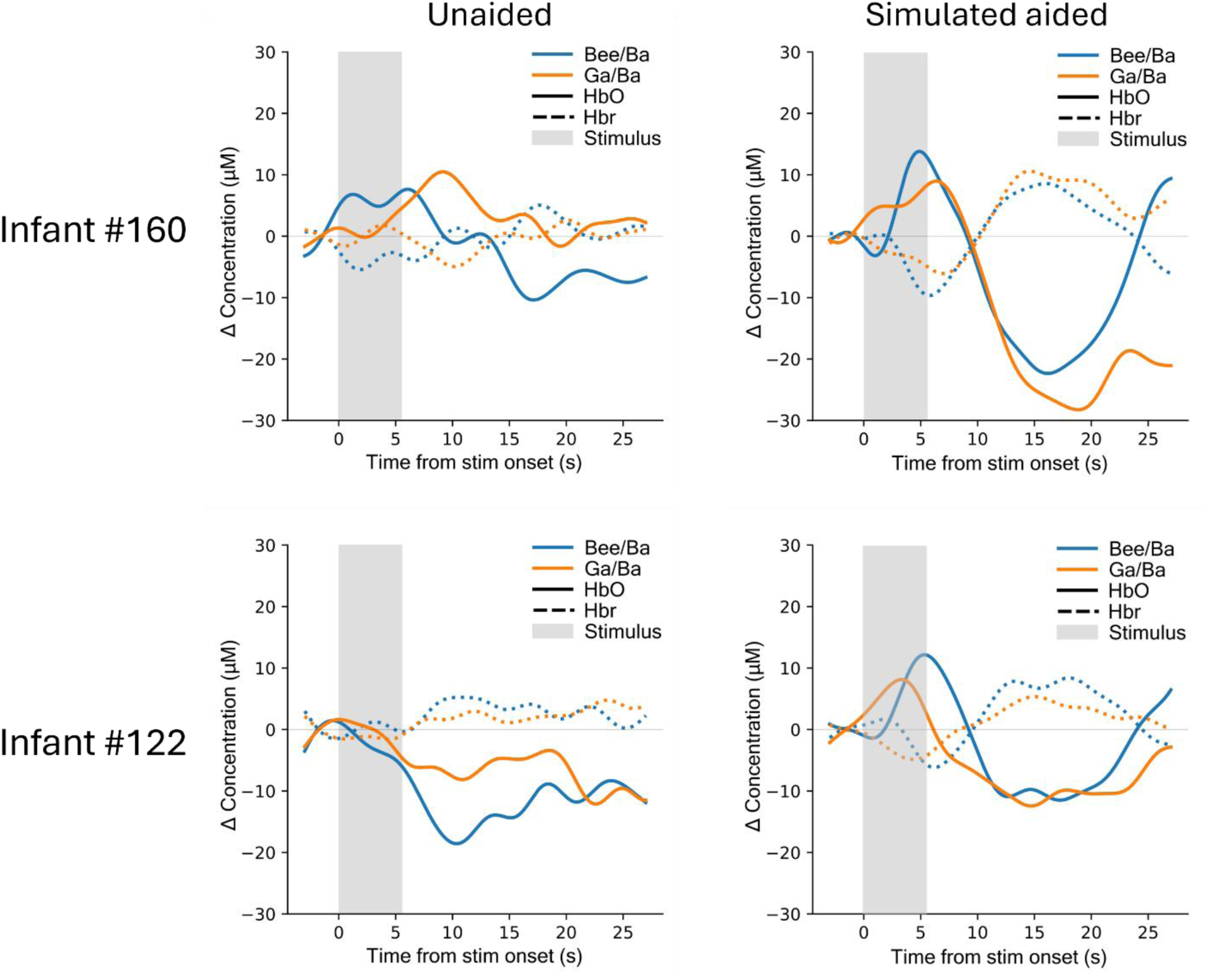
fNIRS discrimination responses (averaged across channels and trials) to 65 dB SPL input signals in left ear for the two infants who were re-tested using a simulated aided condition, in which relevant hearing aid gains were applied directly to the input signals. Top row, infant #160: Bottom row, infant #122: left column, unaided; Right column, simulated aided. In both cases the discrimination response to Ba/Ga did not reach significance in the unaided conditions. All responses are clearer and stronger in the simulated aided condition, particularly to Ba/Ga, demonstrating the potential functional benefit of hearing aids.

## DISCUSSION

This survey of audiologists’ opinions indicated that, without the fNIRS results, they generally thought that hearing aids *would* be of benefit for these infants with a mild loss, except for the very mildest of the hearing losses. This result is consistent with the growing trend for audiologists to recommend hearing aids for mild hearing loss (Walker et al., 2017). The same study showed that, although 94% of infants received a hearing aid, the age of fitting was much older than for other children with hearing loss (Walker et al., 2017). However, in our study, the audiologists did not always agree with each other and there was a wide range of confidence ratings, suggesting that advice to parents can been variable and somewhat audiologist dependent. The wide range of answers and confidence ratings reflect the individual views of audiologists about the *potential* functional effect of the unaided mild hearing loss. Without the fNIRS results, opinions were essentially based on the estimated ASSR hearing thresholds alone.

The additional functional information (cortical detection and discrimination responses) significantly increased the average overall confidence of audiologists in deciding whether a hearing aid would be of benefit, and, for a majority of the infant cases, moved the opinions towards the view that the hearing aid *would* benefit the infant. This is not an unexpected result, since the fNIRS tests (particularly the discrimination tests) are providing direct information about the functional hearing of the individual infant rather than requiring the audiologist to predict this functionality from the estimated hearing thresholds alone.

It is interesting to look at the results of the Ba/Ga discrimination test, as this place-of-articulation contrast is one of the most difficult, especially for people with a hearing loss. In our set of infants with mild loss, we deemed the Ba/Ga response at 65 dB SPL to be present in only 4 out of the 13 cases (31%) for which the test was completed. This low percentage compares starkly with the much higher percentage reported (78%) for 18 infants with normal hearing in McKay et al. (2023) using the same analysis algorithm criteria. Similarly, the easier vowel discrimination test Ba/Bee was deemed present in 8 of 13 cases (62%) compared to 16 out of 18 cases (89%) in the group of normal-hearing infants in McKay et al. (2023). These comparisons underline the potential functional impact of mild hearing loss, especially in early infancy when language development is at its most critical phase.

The audiologists in this study were not the managers of the infants whose data we used to create the cases. However, it is interesting to postulate whether, if they were, they would use the fNIRS results to more confidently communicate to parents the potential benefits of hearing aids (or, if appropriate, to reassure them that hearing aids were not critical at that point in the infant’s life). Further, would an increase in audiologist confidence lead to more parents electing to aid their infant at an early age, and would it help to reduce the ongoing stress of parents, who might be wondering whether they had made the right choice (Lin et al., 2022)? These questions are not possible to answer from this study. However, it is not unreasonable to propose that a direct demonstration of potential functional benefit using simulated aided conditions, as in our pilot testing in two infants, would assist both clinician and parent in making more confident decisions. This process could provide a powerful tool in the management of these infants.

## CONCLUSIONS

Obtaining functional hearing information using fNIRS tests of speech sound detection and discrimination led to audiologists to being more confident in their opinions regarding the potential benefit of hearing aids for individual infants with a mild hearing loss. In a majority of cases, the fNIRS results moved audiologists towards the opinion that the hearing aids *would* be of benefit. Our pilot test procedure using a simulated aided condition is a potentially powerful tool for clinicians and parents for directly demonstrating and understanding the potential benefits of a hearing aid.

## Data Availability

All data produced in the present work are contained in the manuscript

## ACKNOWLEDGEMENTS

We thank the audiology clinics in Hearing Australia, Royal Children’s Hospital, Royal Victorian Eye and Ear Hospital, and Barwon Health as well as various Victorian diagnostic clinics for their help in recruiting newly diagnosed infants with AN, and the many audiologists from around Australia who volunteered to be part of our expert panel. The Bionics Institute acknowledge the support it receives from the Victorian State Government through its operational infrastructure support program.

## Data Sharing

All relevant data is contained in the tables in the manuscript

